# “*Disorganised and patchy, disconnected and confused*”: A multimethod qualitative study with carers and clinicians to develop specifications for two linked models to improve community palliative care in Scotland

**DOI:** 10.64898/2026.12.08.26369961

**Authors:** Sam Quinn, Joanne Cecil, Frank Sullivan, Sarah Mills

## Abstract

**Objectives:** Community palliative care depends on timely access to skilled support and current information across services, but how these functions should be organised and linked is unclear.

To develop stakeholder-informed minimum specifications for two care models: (i) a 24/7 single point of access telephone service and (ii) a shared digital care coordination tool for community palliative care.

**Methods:** Sequential multimethod qualitative study using reflexive thematic analysis. Forty participants across Scotland (11 family carers, 29 clinicians) contributed across three phases: 34 semi-structured interviews (9 carers, 25 clinicians), two mixed focus groups (3 carers, 5 clinicians), and one co-production workshop (6 carers, 8 clinicians).

**Results:** Four themes were identified: (1) reaching skilled support without delay; (2) continuity across services and settings; (3) sharing essential information safely; (4) meeting different needs and circumstances. Participants prioritised rapid human response, clinical capability, ownership of concerns, interoperability with existing records, a concise current care summary, proportionate role-based access and safeguarding. They agreed more readily on these functions than on organisational form, including whether telephone provision should be national or locally delivered. The two models were viewed as interdependent: telephone support required access to current information, while a shared record required an actionable route to human help.

**Conclusions:** Carers and clinicians identified minimum requirements for two linked models. These included rapid access to skilled telephone support and a concise, up-to-date shared record that works across services, avoids duplicate documentation, shows key information in a crisis and uses safe role-based access. Recommendations for delivery are discussed.

**What is already known on this topic:**

- Community palliative care can be fragmented, particularly out of hours and across services; evidence for palliative care telephone advice lines and shared digital care coordination remains unclear.

**What this study adds:**

- Carers and clinicians identified minimum requirements for a 24/7 single point of access service and a shared digital care coordination tool; participants viewed the two models as interdependent and complementary and agreed more strongly what function the models should offer than how they should be organised.

**How this study might affect research, practice or policy:**

- Service development should prioritise rapid access to skilled support, ownership of concerns, current shared information, interoperability and safe access, while allowing delivery to reflect local context; further co-production with people currently receiving palliative care and feasibility testing are needed before implementation.

## INTRODUCTION

Meeting palliative care needs is an international health-system challenge. The World Health Organisation estimates that only 14% of people who need palliative care receive it [1], while the number of people dying with serious health-related suffering is projected to increase by 87% between 2016 and 2060, from 26 million to 48 million people annually [2]. The Scottish Government defines palliative care as holistic care for people of any age with life-shortening conditions, and for their families and carers, centred on what matters to them [3]. Across an illness journey, care commonly involves primary and community care alongside specialist palliative care when needs are more complicated; continuity therefore depends on effective communication, information sharing and access to appropriate expertise [4].

Recent UK stakeholder research has highlighted substantial service-level barriers to meeting palliative care needs. In people with lived experience of life-shortening conditions and professionals involved in palliative care, inability to access required services, poor coordination and continuity, and lack of a single point of contact, including out of hours, were identified as important components of unmet palliative care need [5]. In practice, this may mean symptoms or other sources of suffering are not assessed or managed, required services or medicines are unavailable when needed, or people and their families and carers do not know who to contact when problems escalate [5]. Realist research examining integration between primary and specialist palliative care similarly found that effective partnerships depend on trusted relationships, communication and information sharing, while evidence to guide the organisation of integrated community palliative care is unclear [4].

This lack of continuity of care creates a recurring challenge for community palliative care: providing responsive support across and outside usual working hours while maintaining informational continuity between services. Telephone support is necessarily limited without clinical access to up-to-date care information, while shared records alone cannot address urgent needs. Digital coordination also relies on integration with existing records and workflows, clear responsibility for keeping information current, and equitable access for people and their families and carers [6, 7]. These challenges are shaped by service organisation and geography, with rural palliative care models particularly dependent on coordination across local services, timely specialist input and effective information systems [8].

Scotland provides a useful context through which to examine these problems in community palliative care. Its population was approximately 5.55 million in mid-2024 [9]. NHS Scotland serves this population through 14 territorial Health Boards covering major urban, rural and island populations [10]. In 2026, the Scottish Government announced plans to replace the 14 territorial boards with two strategic boards from April 2028 [11]. In 2021, an estimated 56,416 people who died in Scotland had palliative care needs, representing 89% of all deaths. This number is projected to increase by 12% to 63,353 by 2040, representing 90% of projected deaths [12]. Among 299,361 adults who died in Scotland during 2017-2021, 96.3% used at least one unscheduled care service during the 12 months before death [13]. In the provisional 2025/26 Scottish data, the 57,913 people included spent an average of 89.8% of their final six months at home or in community settings [14]. Together, these findings illustrate the practical challenge for community palliative care as people’s needs increase: much care is provided outside hospital, while use of unscheduled care is common. These mortality-linked measures describe patterns of service use before death but do not define when palliative care should begin.

Improving access to palliative care in the community has become an explicit priority in Scottish health policy. Palliative Care Matters for All (2025-2030) and its 2025-2028 Delivery Plan set an ambition for 24/7 access to palliative care telephone support, alongside integrated palliative care, future care planning and digital future care plans [3, 15].

Previous research has investigated telephone models of support internationally. Goldline, launched at Airedale NHS Foundation Trust in 2013, provides 24-hour, nurse-led support to people thought to be in their last year of life and their carers. The service uses shared electronic patient records to coordinate care with community services. From 1 April 2014 to 30 March 2015, the service recorded 4,533 telephone calls and 573 video consultations. The evaluation reported that 69% of calls occurred outside normal working hours. Of all 5,106 contacts, 39% were resolved by the Goldline team without onward referral [16]. The evaluation documented how the service operated in routine care. Its effect on hospital admissions and patient outcomes remains uncertain. Recent systematic review evidence identified 21 studies of out-of-hours palliative telephone advice lines, but none was experimental and effects on outcomes for people, families and carers, and health systems remained uncertain [17].

Evidence for the shared digital care component in palliative care is also limited. Electronic palliative care coordination systems are digital records designed to make palliative care information available across services. A systematic review identified no experimental evaluations [18], while subsequent studies show that interoperability, fit with routine workflows and clear responsibility for keeping records current shape implementation in practice [6, 7]. Future and emergency care planning data suggest that recorded plans cannot be treated as static. A UK mixed-methods evaluation of the Recommended Summary Plan for Emergency Care and Treatment (ReSPECT) found that plans could become out of date and that emergency treatment decisions did not always reflect recorded recommendations [19]. Review and qualitative studies further show that future care planning is shaped by knowledge and understanding, willingness to discuss death and dying, relationships between people and their families and carers, and prognostic uncertainty, indicating that meaningful plans may need to be developed through ongoing conversation and revisited as circumstances change [20–23].

Current evidence therefore suggests that treating access, information sharing and future care planning as separate challenges risks undermining effective care coordination. What remains unclear is what these services should provide in practice, how their functions should interact, and what requirements stakeholders consider necessary for their effective, equitable and feasible delivery.

This study therefore aimed to develop stakeholder-informed specifications for two linked models in Scotland: (i) a 24/7 Single Point of Access (SPOA) telephone service and (ii) a shared digital care-coordination tool (BRIDGE: Bedside Real-time Information Distributing and Generating for End-of-life), focusing on the content, access and delivery requirements needed for them to work in community palliative care.

## METHODS

### Study design and setting

A qualitative study was conducted across Scotland using one-off semi-structured interviews, focus groups and a co-production workshop to develop stakeholder-informed specifications for two linked models: a 24/7 single point of access (SPOA) telephone service and a shared digital care-coordination record. The research question was framed using SPIDER (Sample, Phenomenon of Interest, Design, Evaluation, Research type), developed for qualitative research [24].

The research team adopted a contextualist lens [25], treating participants’ accounts as meaningful representations of experience while recognising that these were shaped by organisational and social context.

All interviews, focus groups and the workshop were facilitated by SQ (PhD), a male postdoctoral researcher with qualitative and palliative care research experience and additional training in health co-production. None of the participants had a pre-existing relationship with the research team.

### Population and sampling

The target population for the study was people living with life shortening conditions with increasing palliative care needs, or their advocates, family and carers, and clinicians working across primary and secondary care and in-hours and out-of-hours services. Purposive sampling sought variation in professional roles and care settings. Inclusion of protected and marginalised groups was supported by the <u>Fife Centre for Equalities</u>. Sample adequacy was determined using information power rather than data saturation, with recruitment seeking sufficient breadth and depth across stakeholder groups to address the study aims [26].

No people receiving palliative care were ultimately recruited; the implications of this gap are considered in the limitations.

### Recruitment

Recruitment materials were distributed physically and electronically through NHS Fife, NHS Greater Glasgow and Clyde, NHS Highland, NHS Lothian and NHS Tayside, and advertised through newsletters and networks of palliative care organisations. Individuals then self-referred either directly by email to SQ or through a QR-linked Qualtrics form. NHS organisations distributed information but did not identify or directly recruit participants.

### Data collection

Data collection ran from 1 February 2026 to 31 July 2026. Across all three approaches, sessions were conducted by secure video call, telephone or in person and were audio-recorded. Most data collection was remote: four carer interviews were conducted in person in a dedicated room on campus, while all focus groups and the workshop were held online using Microsoft Teams, and no non-participants were present. Recordings were automatically transcribed in Microsoft Teams and checked and corrected by SQ against the recordings; formal field notes were not taken, but all structured outputs generated during the co-production workshop were retained as study data. Four members of the study’s patient and public involvement panel helped develop the interview schedule, monitored project progress as part of study oversight, and provided feedback on the findings.

Topic guides, developed with the study’s patient and public involvement panel, are provided in the supplementary material (S1). The interview guide was piloted before formal data collection.

### Semi-structured interviews

Individual semi-structured interviews (60 mins) were used to elicit personal accounts of receiving and delivering community palliative care and to explore the acceptability and design of the two proposed models in depth, allowing participants to lead on what mattered most to them while the interviewer followed a flexible topic guide [27].

### Focus groups

Two mixed focus groups (1.5 hrs) brought carers and clinicians together to explore agreement and divergence within and between stakeholder groups, using the interaction between participants to surface shared priorities and points of tension that individual interviews may not reveal [28].

### Co-production workshop

A single co-production workshop was used to prioritise and refine requirements collaboratively and to move from identified needs towards agreed specifications [5, 29]. The 2.5-hour workshop included carers and clinicians and used four structured exercises delivered using Mentimeter: word-cloud generation, dot-voting, forced ranking and a free-text “red-lines” task.

### Data analysis and integration

Transcripts from the interviews, focus groups and workshop were managed in NVivo and analysed using inductive reflexive thematic analysis following the six phases of familiarisation, coding, generating initial themes, reviewing themes, defining and naming themes, and writing up [30, 31]. SQ undertook primary coding. Developing codes and interpretations were subsequently reviewed by the wider research team (SQ, JC) and refined through reflexive discussion. No fixed coding tree or codebook was imposed; codes and themes developed iteratively through engagement with the dataset.

Carer and clinician accounts were maintained as separate cases so that the numerically larger clinician sample did not overwhelm carer perspectives, with both groups given equal interpretive standing where views converged.

The three methods were used in sequence. Interview findings informed the focus groups, where emerging themes and requirements were explored and refined. Findings from both the interviews and focus groups were then taken to the co-production workshop, where unresolved issues were examined through structured exercises and requirements were prioritised. This process generated a set of minimum specifications for each model, expressed as “red lines” describing what each model must always and must never do. The final specifications translated the needs identified in interviews and refined in focus groups into practical requirements, informed by the workshop rankings, votes and free-text responses.

### Ethics

The study received NHS Research Ethics Committee approval (IRAS 363496) from Newcastle North Tyneside 2 REC and was sponsored by the University of St Andrews. Participants received written study information at least 24 hours before informed consent was obtained. Participants were offered a shopping voucher as recompensation for their time.

## RESULTS

### Participants

Forty people participated: 11 family carers and 29 clinicians. Thirty-four interviews were completed (nine carers and 25 clinicians). Eight people attended two mixed focus groups (three carers and five clinicians) and 14 attended the co-production workshop (six carers and eight clinicians), with some contributing to more than one method (See supplementary table S2).

Four high-level themes and their subthemes accounted for shared and divergent findings. Participants agreed more readily on the functions required of a SPOA phone line and care coordination tool than on how either should be organised.

### Main themes and subthemes identified from the reflexive thematic analysis

1. Reaching skilled support without delay

a. one clear route and an immediate human response
b. reassurance and de-escalation
c. competence, ownership and follow-through
d. national consistency versus local knowledge
2. Continuity across services and settings

a. fragmented care and repeated storytelling
b. information lost at handover creates clinical risk
c. one digital record sharing and access
d. preserving knowledge of the person
3. Sharing essential information safely

a. a concise emergency summary that includes the person’s wishes
b. practical patient and carer access and contribution
c. information overload versus unrestricted access
d. consent, safeguarding and role based access
4. Meeting different needs and circumstances

a. holistic needs and reliable signposting
b. preparing carers for dying and bereavement

### Theme One: Reaching skilled support without delay

Across carers and clinicians, an acceptable Single Point of Access was described as requiring rapid access to someone with sufficient palliative care knowledge and authority to respond.

Carers particularly emphasised avoiding queues, automated menus and repeated triage when symptoms or concerns escalated out of hours. Knowing that skilled support was available could reduce anxiety and help carers manage a situation at home while further care was arranged.

> “For me, I would want somebody to answer… just someone answer quickly. [There] should not [be] long wait times, [or] having to wait in the queue… they would just be there for the support.” (C03, carer)
>
> “If you have a relationship with the system, [if it] feels like it’s people, and people I trust to help me, I can manage a bit more myself. I don’t panic as much. I don’t get so anxious.” (CLIN11)

Across clinical roles, participants emphasised that speed alone was insufficient. The responder needed enough expertise to assess and advise, access current care information and provide or rapidly obtain prescribing or escalation support. Participants also expected the service to retain responsibility for the concern until it was resolved or clearly handed over, rather than directing callers from one service to another.

> “You don’t want someone on that call who is not skilled. You want someone who knows how to assess, how to calm down and how to redirect and get the right care at the right time for that individual.” (CLIN24)
>
> “The onus shouldn’t be on the patient or the carer… The national helpline… should be the one going, ‘Your patient contacted this helpline. This is advice that was provided. Take over.’” (CLIN22)

There was less agreement about whether this should be delivered nationally or locally. Some participants valued the perceived simplicity and consistency of a national route, while clinicians working in rural and island settings emphasised the importance of local geography, service availability and established professional relationships. The requirement for reliable access was therefore clearer than the preferred organisational model.

> “One central number… the people are getting a panic sometimes, don’t know who to call, and you’ve got one number.” (FG2, focus group participant)
>
> “If you’ve got such a rare island where you’ve got a good team that work together, you don’t necessarily need that single point of contact because you’ve already got your contacts.” (CLIN02)

### Theme Two: Continuity across services and settings

Carers and clinicians described current care as fragmented across services and record systems. Carers reported repeatedly providing the same information to different professionals, while clinicians described entering overlapping information into systems that did not communicate with one another. Information lost or unavailable during handover was regarded as more than an inconvenience because it could lead to decisions that did not reflect the person’s current condition or agreed plan, particularly during out-of-hours, ambulance or hospital care.

> “Our experience … was disorganised and patchy, disconnected and confused… [We need to] join the dots, factually join the dots. But there needs to be a layer of compassion.” (C08, carer)

Clinicians therefore supported shared digital care information only where it connected with, simplified or replaced existing documentation. A separate platform requiring duplicate entry was expected to increase workload, become incomplete and eventually lose clinical trust.

> “Anything that is additional documentation is going to get met with major resistance here, because we already do our notes, do our letters, put a note on portal… I’m already writing up three different things.” (CLIN08)

Continuity was also relational. Carers valued being known by a familiar professional or team because this reduced the need to explain their situation repeatedly and created a sense of safety. Where the same professional could not respond, participants wanted the system to preserve equivalent knowledge of the person, their circumstances and their agreed plan.

### Theme Three: Sharing essential information safely

Both carers and clinicians wanted the shared record to provide a concise and current picture that supported decision-making rather than reproducing lengthy clinical records.

Prioritisation at the mixed co-production workshop, where both groups ranked information together, placed recent changes and symptoms, diagnosis and current condition, future care plans and what mattered to the person, medicines, and emergency or do not attempt cardiopulmonary resuscitation status above lower-priority information such as directories of contacts.

Carers also wanted practical access to information including appointments, letters and medicines, together with clearly defined ways of contributing information such as symptoms, pain or medicines administered.

> “If it was all in one place and you could see it, a little bit like a Google Calendar… that would be really, really, really useful.” (C05, carer)

Views about access varied among respondent types; carers favoured openness and clinicians favoured restriction. Some clinicians supported direct patient access on grounds of ownership and transparency, while carers differed in how much information they wanted themselves or other family members to see. Participants raised concerns about professional terminology, distressing information, misinterpretation, undisclosed diagnoses, coercive family relationships and safeguarding.

> “The patient may have disclosed something negative about the carer… this record is actually the patient’s record and not the carer’s record. It’s confidential information that belongs to the patient… what we might see on the surface [as] a nice caring relationship isn’t always what’s going on when we walk out of the door.” (FG2, clinician)

The emerging direction was therefore proportionate, role-based access that reflected the person’s preferences and confidentiality, with different patient, carer and professional views and protected safeguarding information. Participants did not resolve the precise boundaries between information that should be visible, editable or restricted, leaving these as questions for further co-design.

### Theme Four: Meeting different needs and circumstances

Carers wanted both models to recognise needs beyond physical symptoms, including emotional, spiritual, practical, social and financial concerns. Clinicians generally accepted this broader remit but questioned whether one responder or service could directly provide every form of support. The preferred function was therefore to recognise wider needs and connect people reliably with appropriate support rather than attempt to provide all services through a single route.

> “The only thing I’d want to know is that the person who was at the end of the phone was a person who was thinking holistically rather than medically and biologically.” (C02, carer)

Carers also described a need for clear information about what to expect as dying approached, including bodily changes and practical guidance about what to do. Clinicians regarded this information as useful when it supplemented, rather than replaced, repeated conversations with people and families.

> “I know this might be sounding a bit brutal, but … what can happen to your body, and how things happen… I would rather know.” (C03, carer)

Several requirements spanned these four themes rather than being confined to any single theme. Participants wanted access to reflect palliative care need across life-shortening conditions, including frailty, dementia and multimorbidity, rather than being restricted to cancer. They also cautioned that digital-first delivery could exclude people because of poverty, disability, language, connectivity or limited digital confidence. Telephone and non-digital routes, accessible formats and interpretation were therefore considered necessary alongside digital provision. Trust also depended on proportionate access to information, clear accountability and protection from commercial use, sale or advertising involving personal data.

### Minimum specification

For the Single Point of Access telephone service, requirements covered timely human access, clinical capability, ownership and continuity, an inclusive scope linked to local action, and governance and trust. For the digital care coordination tool, requirements concerned integration with existing workflows, a concise emergency view, proportionate role-based access, patient and carer contribution, information quality, equity and stewardship. A final requirement linked the two models: telephone responders needed access to relevant current information, while the digital record needed to provide an actionable route to human help (Table 1).

**Table 1.** Minimum specification for a SPOA phone line and a digital care coordination app.

| **Priority area** | **Recommended minimum specification** |
|---|---|
| **Single point of access (SPOA)** |  |
| A memorable access route | The service should offer a single, memorable route of access that patients, carers and professionals can reach without having to navigate multiple numbers or services. |
| Skilled support without delay | Calls should be answered by trained clinicians who can offer reassurance and provide clinical or prescribing support without delay. |
| Accessible and holistic | The service should be easy to access and respond holistically to the person's wider needs, not only the immediate clinical problem. |
| **Future care planning app** |  |
| Core record content | The record should hold the person's main diagnoses, current medicines, allergies and CPR status, together with their named lead or main carer, other key contacts and specific future care plans. |
| Current health snapshot | It should include an up to date health snapshot, a 'how the person is now' field, so the record reflects the person's current condition rather than becoming a static plan. |
| Emergency care record at a glance | It should provide a structured, actionable emergency care record that shows the essential minimum at a glance, with a concise summary and more detail only one tap away. |
| Guided data entry | Information should be entered through guided fields and dropdown options rather than large amounts of free text, keeping the record consistent and quick to complete. |
| Plain language | All patient facing information should be written in plain language that patients and carers can easily understand. |
| Staff safety and safeguarding | A protected, staff only safety field is essential to record risks to visiting staff and safeguarding concerns for vulnerable adults in the home. |
| Protected clinical information | A separate protected clinical field should allow other clinical staff to access more detailed clinical information. |
| Paper backup | The app should be supported by a paper version as a backup for times when there is no mobile phone or internet access. |
| Person centred record | The record should be person centred, capturing who the person is and what matters to them so that staff can quickly get to know them. |
| Family, next of kin and legal authority | It should record family dynamics and any conflicts, the next of kin or named person, power of attorney or guardianship arrangements, and who may receive information or share in decisions. |
| Spiritual, cultural and faith needs | It should capture the person's spiritual, cultural and faith needs alongside any specific care values and wishes. |
| Practical access details | It should include practical access details, such as the key safe code and guidance where a property is hard to find or to park near. |

These specifications describe a minimum set of red lines rather than a complete service model. Participants did not resolve several organisational questions, including national versus local delivery, integration with NHS 24/111, referral versus universal access, arrangements for rural and island communities, and the precise boundaries of read and write permissions.

## DISCUSSION

### Main findings

This study highlights a broad agreement between carers and clinicians regarding the fundamental requirements for two models of an effective palliative care coordination system: a 24/7 Single Point of Access (SPOA) telephone service and a shared digital care-coordination tool. Carers primarily focused on reducing the burden of navigating fragmented systems, whereas clinicians were concerned with maintaining clinically safe, sustainable, and workable models of care delivery.

Participants considered both proposed models as essential for high-quality community care, and that they should be provided as one integrated continuity system: rapid human response is unsafe without current information, while a shared record has little value when nobody can act on it.

Participants specified functional guarantees more consistently than organisational form. Public stewardship, confidentiality and no commercial use of data were identified as being key to underpinning trust in both models.

The burden of repeatedly “telling the story” was reported not only as frustrating but also emotionally exhausting, particularly during periods of deterioration or approaching end of life. Family members and informal carers often assumed responsibility for conveying critical information, advocating for the patient and ensuring continuity across settings.

Carers questioned whether information sharing alone would ensure coordinated action. Their comments suggest that integrated records may be most effective when combined with clear professional responsibility for overseeing and coordinating care. Thus, while technological solutions may improve informational continuity, relational continuity and care coordination remain essential components of high-quality palliative care [32].

Carers emphasised the need for a single, memorable 24-hour telephone number that was widely publicised and accessible. They wanted immediate access to an experienced clinician who could understand their concerns, provide advice and take responsibility for resolving problems.

Previous experiences of multiple competing digital platforms had created concerns about duplication, inefficiency and increased administrative burden.

Participants highlighted the need for role-based access arrangements that include ambulance services, care homes, social care providers and specialist palliative care services. Access to current information regarding patient wishes, ceilings of treatment and care plans was viewed as essential to supporting appropriate care and avoiding unwanted interventions.

Participants agreed that a successful SPOA must be staffed by individuals with sufficient clinical expertise to assess and manage symptoms, cope with uncertainty and provide palliative care advice. Responders also require detailed understanding of local service availability, referral pathways and community resources to coordinate effective support.

Ensuring consistent access to experienced professionals across 24 hours requires substantial workforce capacity and investment. Stakeholders acknowledged the need to balance accessibility with workforce sustainability and clinical governance requirements. A single national number connecting callers to local teams emerged as a potential compromise, but was not universally supported.

### What this study adds

In 2024, only eight of 14 Health Board areas reported a direct public palliative care telephone line, with variation in provision and access arrangements [33]. Scotland’s strategy now seeks round-the-clock public and professional advice linked to local services [3, 15]. Across the UK, ten advice-line models have been described, with variation in awareness, responder expertise, ability to arrange action and access to records [34]. The present data therefore support national functional standards, but not necessarily one national delivery architecture. Participants valued reassurance in its own right, alongside clinical advice.

Scottish experience also cautions against assuming that a shared record ensures reliable care coordination. A study of the Key Information Summary in NHS Lothian found variation in how it was used and in how consistently clinicians kept records up to date and complete [35].

In a mixed-methods evaluation, 69% (712 of 1,034) of people who died with an advanced progressive illness had a Key Information Summary, but record creation and updating remained dependent on primary care [36]. Research exploring factors influencing digital care implementation in routine clinical practice across care settings in England similarly shows that parallel logins, limited interoperability, inconsistent contributions and poor record quality erode confidence and use [37]. The care coordination tool’s first red line, replace, connect or simplify, never add another record, is therefore an implementation requirement, not a user preference. The access findings also refine calls for openness. People living with progressive illness and their carers elsewhere want to check accuracy and nominate family access, but remain cautious about editing; a UK survey found that confidence in professionals retrieving recorded preferences when needed was low among carers and moderate among patients [38, 39]. Our participants proposed separate views, permission-based carer access and a protected professional space to support involvement and safeguard the person’s information.

The developed specifications are necessary conditions, not complete models or evidence of benefit. Future work in this area should include a co-design process to develop tools to implement these findings at scale.

### Implications for service development

Future models should therefore aim to provide both a trusted 24/7 point of clinical contact and a shared interoperable care record that minimises duplication while making essential information available across organisational boundaries. Importantly, neither model should be viewed solely as a technological solution.

### Limitations

Converting qualitative themes into explicit recommendations is a recognised approach in palliative care co-production [29]; equal interpretive weighting reduced domination by the larger clinician sample. However, three individuals receiving palliative care expressed interest, but none were successfully recruited; carers were predominantly bereaved, and focus group participation was modest. Self-referral may have favoured people already connected to palliative care networks, and bereaved carers’ priorities may differ from those of families currently providing care. The specifications require validation with people receiving palliative care and their families and carers, technical and legal assessment, and prospective evaluation before commissioning.

## CONCLUSIONS

These findings suggest that successful palliative care coordination systems must address both the experiential priorities of carers and the operational concerns of clinicians. Carers and clinicians prioritise simplicity, continuity and rapid access to support, while clinicians focus on information quality, clinical competence and service sustainability. Future development should therefore protect the minimum functions identified here while allowing delivery to reflect local context. A learning health system approach could support ongoing evaluation and improvement as the models are developed [40]. Further co-production with people currently receiving palliative care, followed by technical, legal and feasibility testing, is needed before either model is implemented at scale.

## Data Availability

Data are available upon reasonable request. Requests for de-identified data should be directed to the corresponding author. Given the sensitive nature of participants’ accounts, the research team will review each request in line with participant consent and ethics approval, taking into account the risk of identifying participants.

