## Supplementary material for "“*Disorganised and patchy, disconnectedand confused*”: A multimethod qualitative study with carers and clinicians to develop specifications for two linked models to improve community palliative care in Scotland": Supp 1.

**Supplementary material S1.**
**Interview Schedules**

### Interview Schedule – Patient

**Study Title: Improving access to and delivery of end of life care within the community: A qualitative approach to understand the voices of patients, carers, and clinicians.**

**Introduction script***:* Hello, I’m [name] a Research Fellow at the University of [Name]. Thank you for speaking with me today.

This study is about experiences of care around death (often called palliative care) in the last year of life. People receiving and providing this care often face gaps in communication and difficulties getting timely help, especially out of hours. We’re exploring two linked ideas that might help:

- **a 24/7 Single Point of Access (SPOA) helpline**, led by experienced clinicians who can assess concerns, give advice, and coordinate the right response from community, primary care, out-of-hours or hospice teams (with hospital or ambulance only when necessary); and
- a shared digital tool called **B.R.I.D.G.E. (Bedside Real-time Information Distributing and Generating for End-of-life**) that brings key information together in one place (for example clinic letters, test results), alongside patient-added information (like who and what is important to me), with simple practical features (e.g., appointment calendar, reminders, and signposting to support services).

I’m interested in your experiences, what matters to you, and your views on whether and how these ideas could help. The interview will last about 45–60 minutes. With your permission, I’ll audio-record so I don’t miss anything. If it’s ok with you, I’ll begin recording now. Participation is voluntary, and you can withdraw any point, up until 7 days after the interview, before your data is anonymised. What you say will be used in anonymised form in reports and publications.

Do you have any questions before we start? [*Answer any questions and ensure audio is recording*].

If we touch on anything you don’t want to discuss, please tell me, and we can pause, move on, or stop. I’ll share a short document with support contacts at the end. You will also have the opportunity to ask any questions you might have about the project.

| **Question** | **Prompt(s)** |
| --- | --- |
| **Warm-up and context** | |
| To begin, could you tell me a little about your current situation and the kinds of care you are receiving just now? | • Diagnosis<br>• Services involved<br>• Where care usually happens (home, clinic, hospital)<br>• Who you contact first when something changes |

| | |
| --- | --- |
| Thinking about the last year or so, what has worked well in your care, and what has been more difficult? | • For you and for those supporting you<br>• Ask for examples to articulate these aspects |
| **Unscheduled / out-of-hours experiences** | |
| Can you tell me about any times you needed help out of hours or in an urgent situation? | • Who you contacted<br>• How easy it was to reach the right person<br>• What happened next |
| When urgent help was needed, did services share information well enough to avoid your having to repeat your story?<br>Could services access information from other services supporting you? | • Repeating history<br>• Conflicting advice<br>• Being sent to the hospital when you would rather be at home |
| **Communication, information and 'what matters'** | |
| What information about you do different professionals need, and what information do you need from them? | • Medical information versus personal 'what matters to me'<br>• Any information that is often missed |
| How do you prefer to be involved in decisions about your care, and what helps you feel in control? | • Advance plans<br>• Who should be included in conversations<br>• Preferred ways to communicate |
| **Reactions to a 24/7 Single Point of Access (SPOA) helpline**<br>Brief reminder: a single phone number, 24/7, answered by experienced clinicians who assess the concern, give advice, and coordinate the most appropriate response from community, GP in-hours/out-of-hours, hospice, or—only when necessary—ambulance/hospital. | |
| What is your first reaction to the idea of a single 24/7 helpline for palliative concerns? | • Helpful or not<br>• When would you call<br>• What you would hope to happen |
| In your view, what should the person on that helpline be able to do for you there and then? | • Advice and reassurance<br>• Arranging a visit<br>• Access to medication changes<br>• Updating those involved in your care |
| What would make it easy, or hard, for you to use such a helpline? | • Language or hearing needs<br>• Cost<br>• Waiting times<br>• Info sharing – might not want relatives to know |
| Are there any risks or worries about a single helpline? | • Repeating your story<br>• Being sent to the hospital<br>• Actions being initiated you do not explicitly agree to |

| | |
| --- | --- |
| **Reactions to the BRIDGE digital care-coordination tool**<br>Brief reminder: a shared digital record bringing clinical information together, plus patient-added information like “what matters to me”, with a simple calendar and signposting—aiming to reduce repetition and help teams coordinate. | |
| What is your first reaction to the idea of a shared digital record and a simple app or portal for coordinating care? | • What would make it useful, or not, for you |
| If BRIDGE existed, what top three things would you most want it to include or do for you? (See reminder above). | • Test results and letters in one place<br>• Key contacts<br>• Appointment reminders<br>• Practical signposting |
| Who should be able to see parts (specific/all) of the information held on a shared digital record? | • GP, District nurses, Out of hours, Hospice, Ambulance<br>• Patient, family or carer<br>• HSCP support- e.g. home carers |
| Who should be able to add or edit the shared digital record? | |
| What personal information, for example who or what is important to you, would you be comfortable adding? What would you prefer not to include? | • Preferences about home or hospital<br>• Spiritual or cultural needs |
| How could BRIDGE work for people who do not use smartphones or the internet? | • Printed summaries<br>• Carers' access<br>• Phone-based alternatives |
| What would help you feel confident about privacy and security? | • Information security<br>• Logs of who has accessed |
| **Equity, access and inclusion** | |
| What would help make these ideas fair and usable for everyone? | • Interpreters or translation<br>• Large print or Easy Read<br>• Rural access<br>• Free to use |
| **Benefits, risks and safeguards** | |
| If these ideas worked well, what difference would you hope to notice in day to day life? | |
| What unintended problems should we watch out for, and how could we prevent them? | • Digital exclusion<br>• Over-reliance on phone lines<br>• Too many alerts |
| **Practicalities and preferences** | |

| | |
| --- | --- |
| Thinking about follow up, what would a good follow up look like after you have called the helpline or updated BRIDGE? | |
| **Final thoughts** | |
| Is there anything important we have not covered that you would like to add or ask us about? | • Reflections, hopes, concerns |

#### Closing Remarks

Thank you for your time and for sharing your experience. I’ll stop the recording now. Here is the brief debrief sheet with support contacts and details on how to withdraw your data within 7 days if you choose to. If you’re interested, we’re also running focus groups and co-design workshops later in the project would you like us to contact you about those?

[*The researcher provides the £20 “Thank you” voucher for participation*].

**Supplementary material S1.**
**Interview Schedules**

### Interview Schedule – Clinician

**Study Title: Improving access to and delivery of community care around death: A qualitative approach to understand the voices of patients, carers, and clinicians.**

**Introduction script***:* Hello, I’m [name], a Research Fellow at the University of [name]. Thank you for speaking with me today.

This study is about experiences of care in the last year of life (end of life/palliative care). People receiving and providing this care often face gaps in communication and difficulties getting timely help, especially out of hours. We’re exploring two linked ideas that might help:

- **a 24/7 Single Point of Access (SPOA) helpline**, led by experienced clinicians who can assess concerns, give advice, and coordinate the right response from community, primary care, out-of-hours or hospice teams (with hospital or ambulance only when necessary); and
- a shared digital tool called **B.R.I.D.G.E. (Bedside Real-time Information Distributing and Generating for End-of-life**) that brings key information together in one place (for example clinic letters, test results and contacts), alongside patient-added information (like who and what is important to me), with simple practical features (e.g., appointment calendar, reminders, and signposting to support services).

I’m interested in your practice and your views on whether and how these ideas could support safe, joined-up care. The interview will last about 45–60 minutes. With your permission, I’ll audio-record so I don’t miss anything. Participation is voluntary; you can withdraw your data up to 7 days after the interview, before it’s anonymised. What you say will be kept confidential and used in anonymised form in reports and publications.

Do you have any questions before we start? [*Answer any questions and ensure audio is recording*].

If we touch on anything you don’t want to discuss, please tell me, and we can pause, move on, or stop. I’ll share a short document with support contacts at the end.

| Question | Prompts |
| --- | --- |
| **Warm-up and context** | |
| To begin, could you tell me about your role, setting and typical involvement with people in their last year of life? | • In-hours or out-of-hours<br>• Primary, secondary or community<br>• Usual case-mix<br>• Typical points of contact |
| From your perspective, what currently works well in community palliative care, and where do you encounter the biggest friction points? | |
| **Unscheduled / out-of-hours experiences** | |
| Thinking about recent urgent episodes, what does a typical pathway look like from first contact to resolution? | • Decision points<br>• Time-critical steps |

| | |
| --- | --- |
| In urgent situations, how complete and timely is the information you receive? | • Medication lists<br>• Anticipatory information (e.g., Anticipatory Care Planning (ACP), electronic Key Information Summary (eKIS), Recommended Summary Plan for Emergency Care and Treatment<br>• Personal preferences |
| What factors most influence the decision to escalate (for example, home versus hospital), and where does uncertainty sit? | • Risk tolerance<br>• Safety-netting<br>• Carer capacity |
| How do handovers and next-day follow-up usually happen after an urgent contact? Does any information get lost? | |
| **Communication, information and 'what matters'** | |
| If you could specify a minimum useful dataset for safe community and out-of-hours decision-making, what would it include? | • Diagnoses, Care goals, Key contacts, Preferred place of care |
| How do you currently access or record patient-generated information, and how should this be presented to be clinically useful? | |
| How can we reduce documentation burden while maintaining a high-quality record? | • Structured fields versus free text<br>• Auto-generated summaries from electronic health records |
| **Reactions to a 24/7 Single Point of Access (SPOA) helpline**<br>Brief reminder: a single phone number, 24/7, answered by experienced clinicians who assess the concern, give advice, and coordinate the most appropriate response from the community, GP in-hours/out-of-hours, hospice, or—only when necessary—ambulance/hospital. | |
| What is your first reaction to a single 24/7 helpline for palliative concerns in the community? | • Likely use cases<br>• Clinical scope |
| What would you see as the core capabilities and limitations of the SPOA? | • Triage<br>• Clinical advice<br>• Arranging visits<br>• Authorising changes<br>• Crisis de-escalation |
| What competencies should SPOA clinicians have, and what training or supervision model would you expect? | • Palliative expertise<br>• Communication<br>• Decision support |
| How should SPOA integrate with the existing services you work with? | • GP in-hours, community nursing, hospice teams, NHS24, Scottish Ambulance Service |
| Operationally, what would a good handover and next-day follow-up from SPOA look like? | |
| What are the main risks you foresee, and how should we mitigate them? | |
| **Reactions to the BRIDGE digital care-coordination tool**<br>Brief reminder: a shared digital record bringing clinical information together, plus patient-added information like “what matters to me”, with a simple calendar and signposting—aiming to reduce repetition and help teams coordinate. | |

| | |
| --- | --- |
| First reaction: where could a shared digital record add the most value in your day-to-day practice? | • Out-of-hours decisions<br>• Handovers |
| If you had to choose, what top three features would BRIDGE need on day one to be worth using? | • One-page summary<br>• Medicines and anticipatory medicines<br>• Recent changes log |
| What are the appropriate consent, privacy and audit expectations for BRIDGE? | • Patient or carer permissions<br>• Viewing logs |
| How should BRIDGE handle patient or carer contributions (for example, notes, preferences) to support care without overwhelming the clinical record? | • Summaries (to avoid overload)?<br>• Free text vs prescriptive questions |
| What are the main risks you foresee with a BRIDGE system, and how should we mitigate them? | |
| **How SPOA and BRIDGE could work together** | |
| Picture a typical evening crisis. How should SPOA and BRIDGE interact in real time to support safe, efficient decisions? | |
| **Equity, access and inclusion** | |
| What practical steps are needed to ensure SPOA and BRIDGE are equitable and inclusive across the populations you serve? | • Disability-friendly formats, Digital literacy, Cost, Carers' capacity, language/interpretation |
| **Implementation and change** | |
| What would help adoption in your service, and what would hinder it? | • Local champions, Training, Time to learn |
| If piloting locally, which outcomes/metrics would demonstrate benefit (for SPOA and BRIDGE)? | |
| **Final thoughts** | |
| Is there anything important we have not covered that you would like to add? | • Reflections, concerns, opportunities |

#### Closing Remarks

Thank you for your time and for sharing your experience. I’ll stop the recording now. Here is the brief debrief sheet with support contacts and details on how to withdraw your data within 7 days if you choose to. If you’re interested, we’re also running focus groups and co-design workshops later in the project would you like us to contact you about those?

[*The researcher provides the £20 “Thank you” voucher for participation*].
