## Supplementary material for "“*Disorganised and patchy, disconnectedand confused*”: A multimethod qualitative study with carers and clinicians to develop specifications for two linked models to improve community palliative care in Scotland": Supp 2.

**Supplementary table S2. Breakdown of participants: carers and clinicians.**

| ID | Additional information | Health board | Interview | Focus group | Co-production workshop |
| --- | --- | --- | --- | --- | --- |
| 1 | Cared for brother-in-law (cardiac), sister (cancer), wife (respiratory) | Borders, Fife | ✓ | | ✓ |
| 2 | Cared for mother (frailty/dementia), father (organ failure) | Fife | ✓ | | ✓ |
| 3 | Cared for father-in-law (cancer), father (cancer), mother-in-law (cancer) | Ayrshire and Arran, Tayside | ✓ | | |
| 4 | Cared for wife (cancer) | Fife, Glasgow, Tayside | ✓ | | |
| 5 | Cared for husband (cancer) | Fife, Tayside | ✓ | | |
| 6 | Cared for sister (cancer) | Tayside | ✓ | | ✓ |
| 7 | Cared for son (cancer) | Fife | ✓ | | |
| 8 | Cared for mother-in-law (cancer), father-in-law (cancer) | Highland | ✓ | | |
| 9 | Cared for mother (cancer) | Tayside | ✓ | ✓ | ✓ |
| 10 | Cared for husband (cardiac) | Glasgow | | ✓ | ✓ |
| 11 | Cared for wife (cancer) | Glasgow | | ✓ | ✓ |
| | | | 9 | 3 | 6 |

| ID | Additional information | Health board | Interview | Focus group | Co-production workshop |
| --- | --- | --- | --- | --- | --- |
| 1 | Nurse | Fife, Forth Valley, Grampian, Tayside | ✓ | ✓ | |
| 2 | Palliative care nurse | Glasgow | ✓ | | |
| 3 | General Practitioner | Fife | ✓ | | |
| 4 | Community nurse | Tayside | ✓ | | |
| 5 | Palliative medicine doctor | Dumfries and Galloway, Highland, Tayside | ✓ | | |
| 6 | Community nurse | Tayside | ✓ | | |
| 7 | Community nurse | Orkney | ✓ | ✓ | |
| 8 | General Practitioner | Glasgow | ✓ | | |
| 9 | General Practitioner | Forth Valley | ✓ | | |
| 10 | Palliative medicine doctor | Glasgow | ✓ | | |
| 11 | Community nurse | Forth Valley | ✓ | | ✓ |
| 12 | Community nurse | Tayside | ✓ | | |
| 13 | Palliative medicine doctor | Glasgow | ✓ | | |
| 14 | Palliative care nurse | Forth Valley, Lanarkshire | ✓ | | |
| 15 | Palliative medicine doctor | Ayrshire and Arran, Glasgow | ✓ | | |
| 16 | Community nurse | Tayside | ✓ | | |

| ID | Additional information | Health board | Interview | Focus group | Co-production workshop |
|---|---|---|---|---|---|
| 17 | Health and social care professional | Fife | ✓ | | |
| 18 | Palliative medicine doctor | Tayside | ✓ | | ✓ |
| 19 | General Practitioner | Tayside | ✓ | | |
| 20 | Palliative care professional | Glasgow, Lothian | ✓ | | |
| 21 | Occupational therapist | Fife | ✓ | ✓ | ✓ |
| 22 | Nurse | Highland | ✓ | | |
| 23 | Community nurse | Fife | ✓ | | |
| 24 | Health and social care professional | Tayside | ✓ | | ✓ |
| 25 | Nurse | Shetland | ✓ | | ✓ |
| 26 | Care home staff | | | ✓ | |
| 27 | Community nurse | Dumfries and Galloway | | ✓ | ✓ |
| 28 | General Practitioner | Glasgow | | | ✓ |
| 29 | Community nurse | Western Isles | | | ✓ |
| | | | 25 | 5 | 8 |
